# Preoperative Cerebral Arteriolosclerosis is Associated with Postoperative Delirium in Older Noncardiac Surgery Patients

**DOI:** 10.64898/2026.12.20.26371053

**Authors:** Samuel Teshome, Tyler Reekes, Jeffrey Browndyke, Mary Cooter Wright, Piper Boykin, Noah Timko, Bethany Hsia, John Park, Micheal Bennett, Heather E. Whitson, Harvey J. Cohen, Joseph P. Mathew, Miles Berger, Michael Devinney, Collaborators

## Abstract

**Background:** Cerebral small vessel disease (CSVD) affects 20-50% of older surgical patients, but the relationship of CSVD with postoperative delirium risk is poorly understood. One MRI-derived measure of CSVD is the ARTerioloSclerosis (ARTS) score, which combines a deep learning–derived measure of white matter hyperintensity volume, diffusion MRI measures, and demographic information to determine the likelihood of cerebral arteriolosclerosis.

**Methods:** We performed a secondary analysis of 325 surgical patients age 60 or older with preoperative brain MRI, postoperative delirium assessments, and plasma and cerebrospinal fluid sampling. Associations between ARTS scores and delirium were analyzed with logistic regression, adjusted for study, age, sex, surgery duration, and baseline cognition. Secondary analyses examined correlations of ARTS with preoperative cerebrospinal fluid-to-plasma albumin ratio (CPAR) and preoperative-to-24-hour postoperative change in CPAR, a marker of blood-brain barrier permeability.

**Results:** ARTS was higher among those who developed delirium (n=51) versus those who did not (median: −0.43 vs −0.50, n=325; p=0.029). Higher ARTS scores were associated with greater odds of postoperative delirium after adjustment for study, age, sex, surgery duration, and baseline cognition (OR per SD [0.16-unit] increase, 1.45; 95% CI, 1.02–2.08, n=320; p=0.041). ARTS was not correlated with preoperative CPAR (rho=−0.057; p=0.318) or preoperative-to-24-hour postoperative CPAR change (rho=0.052; p=0.578).

**Conclusions:** Higher preoperative ARTS scores were associated with postoperative delirium after accounting for baseline cognition and other clinical factors. These findings suggest that cerebral small vessel pathology may represent a form of latent brain vulnerability to delirium.

## Introduction

Postoperative delirium is an acute disturbance in attention and awareness that affects approximately 20% of older adults after noncardiac surgery.^1^ It is associated with longer hospital stays, greater healthcare costs, increased mortality, and dementia risk.^1–3^ Preclinical Alzheimer’s disease pathology and pre-existing cognitive impairment have also been associated with delirium.^1, 4, 5^ Cerebral small vessel disease (CSVD) is an important contributor to age-related cognitive impairment and dementia and commonly co-occurs with Alzheimer’s disease pathology.^6, 7^ However, the relationship between preoperative CSVD and postoperative delirium remains poorly understood.

CSVD affects around 20-50% of older surgical patients,^8–10^ and may increase delirium risk by increasing the brain’s vulnerability to perioperative stress.^3^ Neuroimaging and neuropathologic studies have established CSVD as an important contributor to cognitive impairment and dementia,^11^ but studies examining associations between conventional MRI markers of CSVD, such as white matter hyperintensities, and postoperative delirium have yielded inconsistent results.^10, 12^

Blood-brain barrier (BBB) dysfunction has been implicated in CSVD and may represent an additional mechanism linking small vessel pathology to brain vulnerability to delirium.^13^ The cerebrospinal fluid-to-plasma albumin ratio (CPAR) is an indirect measure of BBB permeability and is elevated in older patients with vascular dementia and cognitive impairment.^14^ In a recent study, we found that greater preoperative-to-24-hour postoperative increases in CPAR were associated with a higher incidence of postoperative delirium.^15^ These findings suggest that BBB dysfunction and structural manifestations of CSVD may represent complementary dimensions of cerebrovascular brain vulnerability to delirium.

One major pathologic finding in CSVD is cerebral arteriolosclerosis, characterized by fibrotic thickening and remodeling of small penetrating arteries and arterioles.^16^ Cerebral arteriolosclerosis is associated with cognitive impairment and commonly coexists with Alzheimer’s disease pathology,^1, 11, 16^ each of which has been associated with delirium risk.^1, 4^ However, conventional MRI markers of CSVD largely reflect downstream tissue injury rather than the underlying small-vessel pathology itself, which has historically required neuropathologic examination.^16^

To enable in-vivo estimation of cerebral arteriolosclerosis, an automated MRI-derived classifier of ARTerioloSclerosis (ARTS) was developed using MRI features associated with arteriolosclerosis and trained against neuropathologic ratings obtained at autopsy.^17–19^ The ARTS score combines age and sex with white matter hyperintensity (WMH) volume and fractional anisotropy to estimate the likelihood of cerebral arteriolosclerosis, with higher scores indicating a greater likelihood of arteriolosclerosis. Higher ARTS scores have been associated with cognitive decline, incident dementia, stroke, and cortical thinning,^19–21^ but it is unknown whether higher ARTS scores are a marker of postoperative delirium risk.

We therefore examined whether preoperative cerebral arteriolosclerosis burden, estimated using ARTS, was associated with postoperative delirium independently of baseline cognitive function in older adults undergoing major noncardiac surgery. In secondary analyses, we examined whether ARTS was associated with preoperative CPAR or preoperative-to-24-hour postoperative change in CPAR. To address these objectives, we analyzed data from three similarly designed prospective surgical cohort studies.

## Methods

### Study Information

We performed a secondary analysis of older adults undergoing noncardiac, non-neurologic surgery who participated in the following prospective observational cohort studies at Duke University Medical Center: MADCO-PC (Markers of Alzheimer’s Disease and Cognitive Outcomes after Perioperative Care),^22^ INTUIT (Investigating NeuroinflammaTion UnderlyIng postoperative brain connectivity changes, postoperative cogniTive dysfunction),^23^ and ALADDIN (Low Neurophysiologic Resistance to Anesthetics as a Marker of Preclinical/Prodromal Alzheimer’s Disease and Neurovascular Pathology, Delirium Risk and Inattention). All studies were approved by the Duke University Health System Institutional Review Board, and all participants provided written informed consent prior to study participation in accordance with the Declaration of Helsinki.

### Participant Criteria

Participants were adults aged ≥ 60 undergoing major noncardiac, non-neurologic surgery, scheduled to last ≥ 2 hours in duration. Exclusion criteria included body mass index >42 kg/m², anticoagulation that precludes safe lumbar puncture, recent head injury, administration of chemotherapy with known neurocognitive effects, and immunosuppressive therapies that impact neuroinflammation. ALADDIN excluded surgical procedures that precluded placement of the study EEG cap.

For this analysis, only participants who had preoperative brain MRI of sufficient quality for ARTS processing and at least one complete postoperative delirium assessment were included in the primary analysis cohort. Preoperative CPAR measurement was required for the secondary analysis. Participants were not excluded based on preoperative cognitive performance in any study.

### Delirium Assessments

Postoperative delirium was assessed using validated instruments: the Confusion Assessment Method (CAM), 3-minute diagnostic CAM (3D-CAM), and CAM-ICU, supplemented by validated medical record review in MADCO-PC and INTUIT.^24–27^ MADCO-PC participants were assessed daily using the Confusion Assessment Method (CAM), with a skip pattern in which each assessment was terminated after the inattention component if the patient did not exhibit inattention. INTUIT and ALADDIN participants were assessed twice daily using the 3D-CAM through postoperative day 5 and 7, respectively.^22, 23^ In all three studies, the CAM-ICU was used when participants were unable to complete a verbal assessment.

### Baseline Cognitive Assessment

Cognition was assessed with the Montreal Cognitive Assessment (MoCA) in ALADDIN and the Mini-Mental State Examination (MMSE) in INTUIT and MADCO-PC. ^28, 29^ For cross-study comparison, MMSE scores were converted to MoCA-equivalent scores using the equipercentile crosswalk, which matches MMSE and MoCA scores of equal percentile.^30^

### CSF and plasma albumin measurement

Cerebrospinal fluid (CSF) was collected with sterile lumbar puncture using our protocol that minimizes complications,^31^ before surgery and again 24 hours after surgery (only in MADCO-PC and INTUIT participants). At the same time points, blood was collected and processed for plasma as previously described.^15^ CSF and plasma were processed, aliquoted, and stored at −80°C until batched analysis for albumin levels, which were measured with immunoturbidimetry and bromocresol purple binding, respectively.^15^

### MRI Acquisition and Processing

Imaging data were acquired at the Duke Brain Imaging and Analysis Center on a 3T GE Signa MR750 MRI scanner (GE Healthcare, Waukesha, WI, USA) equipped with an 8-channel (MADCO-PC/INTUIT) or 48-channel (ALADDIN) receive-only head coil. MADCO-PC/INTUIT anatomical data comprised of a high-resolution T1-weighted fast spoiled gradient-echo volume (oblique axial acquisition, TR 6.93 ms, TE 3.0 ms, 11° flip angle, 136 contiguous 1-mm slices, 256 × 256 matrix, 256-mm field of view) and a T2-weighted fluid-attenuated inversion recovery (FLAIR) volume (90° flip angle, 68 contiguous 2-mm slices, 128 × 128 matrix, 256-mm field of view).^23^ Whole-brain diffusion-weighted data used a single-shot echo planar imaging (anterior-to-posterior phase encoding, TE 80.8 ms, 90° flip angle, contiguous 2-mm slices, 128 × 128 acquisition matrix reconstructed to 256 × 256), with 25 diffusion directions at b = 1000 s mm⁻² and two non-diffusion-weighted (b = 0) images. A reverse phase-encoded acquisition was obtained in the ALADDIN cohort only.

### ARTS Score Derivation

Preoperative ARTS scores were calculated using a previously developed MRI-based classifier trained to distinguish moderate-to-severe cerebral arteriolosclerosis from none-to-mild cerebral arteriolosclerosis at autopsy.^18^ Higher ARTS scores were subsequently shown to correlate with greater neuropathologic severity.^18^ ARTS segments white matter hyperintensities from T1-weighted and T2-weighted FLAIR images using a fully convolutional neural network,^32^ and extracts fractional anisotropy from white matter regions most strongly associated with arteriolosclerosis at autopsy.^18^ A logistic regression classifier combines these imaging features with age and sex to generate the ARTS score.^18^

### Statistical Analysis

All primary analyses were performed in R version 4.5.2 using RStudio version 2026.01.0+39. All tests were two-sided, with statistical significance defined as *P* < 0.05. Preoperative ARTS distributions were compared between participants with and without delirium using the Wilcoxon rank-sum test, with a Hodges–Lehmann location-shift estimate and 95% confidence interval. The association of ARTS with postoperative delirium was assessed via multivariable logistic regression modeling.

All primary outcome models adjusted for study cohort (ALADDIN versus MADCO-PC/INTUIT) because of cohort differences in delirium incidence in ALADDIN compared to MADCO-PC and INTUIT. Other model covariates included age, sex, surgery duration, and baseline cognitive function as prior studies have found relationships of these factors with postoperative delirium.^1^ Although age and sex are components of the ARTS classifier, both were retained as covariates to determine whether ARTS was associated with postoperative delirium beyond the contribution of its demographic components. Surgery duration was included as a covariate because it reflects operative exposure (and perioperative stress) and has previously been associated with postoperative delirium. Odds ratios were reported with 95% Wald confidence intervals. ORs for age, surgery duration, and baseline MoCA score were expressed per 5 years, 1 hour, and 1 point, respectively. The ARTS association was expressed per 1 standard deviation (0.161 units) increase, consistent with prior studies.^19, 20^ In an exploratory analysis, we evaluated a previously published ARTS threshold of −0.47, derived using Youden’s index to distinguish vascular cognitive impairment from young cognitively unimpaired controls.^33^ Postoperative delirium was compared between participants above versus at or below this threshold using logistic regression.

Effect modification by baseline cognition was evaluated by adding an ARTS×MoCA interaction term. Adjusted delirium probabilities were estimated from the primary main-effects model and visualized using standardized MoCA scores of 19, 25, and 29, corresponding to the 10th, 50th, and rounded 90th percentiles.

Spearman rank correlation assessed associations of preoperative ARTS with preoperative CPAR and with preoperative-to-24-hour postoperative CPAR change. Change analyses were only done in participants with available postoperative CSF and plasma measurements.

## Results

### Study Cohort and Participant Characteristics

Of 344 participants with preoperative brain MRI that could be processed by the ARTS tool kit, four were excluded after manual review of every ARTS-generated WMH mask due to poor scan/segmentation quality, leaving 340 participants with valid ARTS scores (Figure 1).

**Figure 1.**
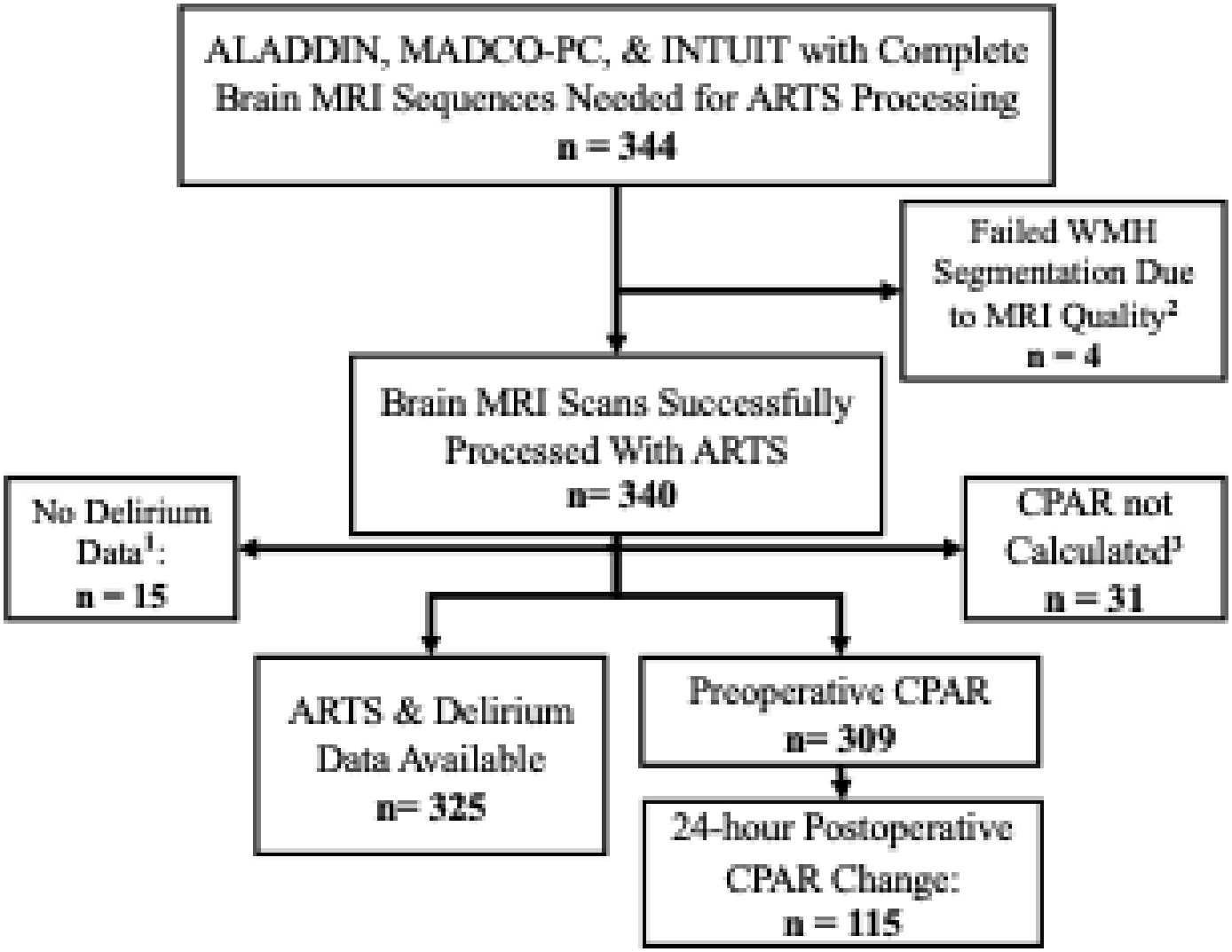
Study Flow Diagram. ALADDIN = Low Neurophysiologic Resistance to Anesthetics as a Marker of Preclinical/Prodromal Alzheimer’s Disease and Neurovascular Pathology; INTUIT = Investigating NeuroinflammaTion UnderlyIng postoperative brain connectivity changes, postoperative cogniTive dysfunction; MADCO-PC **=** Markers of Alzheimer’s Disease and Cognitive Outcomes after Perioperative Care; CPAR = CSF to Plasma Albumin Ratio; ARTS = Brain ARTeriolosclerosis Score; WMH = White Matter Hyperintensities ^1^Postoperative delirium outcomes were unavailable for 15 participants because of preoperative withdrawal (n=8), surgery cancellation (n=2), absent postoperative delirium assessments (n=2), intraoperative death (n=1), aborted surgery (n=1), or postoperative withdrawal (n=1). ^2^All ARTS-generated WMH masks were independently reviewed by two clinical research team members; scans with segmentation errors (e.g., non-brain tissue labeled as WMH) were excluded. ^3^CPAR not calculated when CSF or plasma was unavailable for measurement

Fifteen of those with valid scores lacked postoperative delirium outcomes, leaving 325 participants in the primary delirium analysis, of whom 51 (15.7%) developed delirium. Of the 340 participants with available preoperative ARTS scores, preoperative CPAR was available for 309 participants and paired preoperative and 24-hour postoperative CPAR measurements were available for 115 participants. Participants who developed delirium had fewer years of education (p<0.001), longer surgery duration (p = 0.002), and lower preoperative MoCA scores (p<0.001; Table 1). Participants were broadly similar across the included studies; however, ALADDIN participants were older, had higher median ARTS scores, lower median BMI, and lower preoperative MoCA scores than in MADCO-PC and INTUIT (Supplementary Table S1 and Figure S1). Demographic characteristics were broadly similar between included and excluded participants with available data (Supplemental Table S2).

**Table 1.**
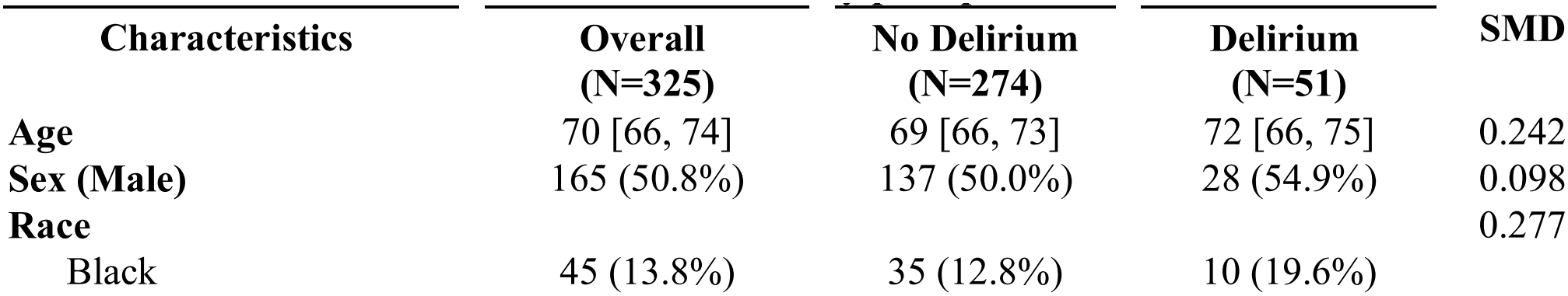
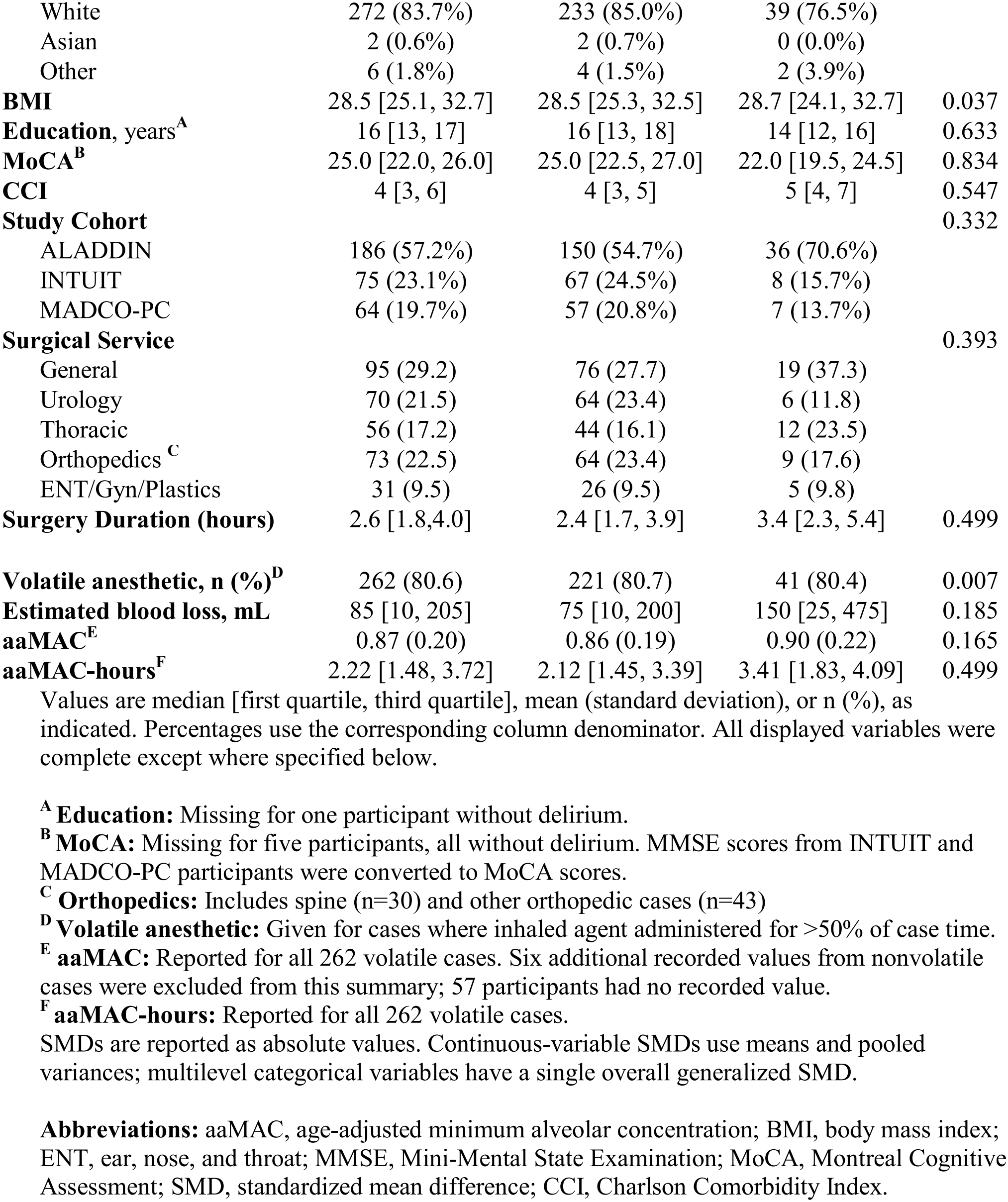
Cohort characteristics b y postoperative delirium status.

### Postoperative Delirium

Preoperative ARTS scores were higher among participants who developed postoperative delirium compared to those who did not (median ARTS =−0.43 [IQR -0.53, -0.35]) vs no delirium=−0.50 [IQR -0.58, -0.39]; Wilcoxon p=0.029; Figure 2). The Hodges–Lehmann estimated location shift was 0.051 ARTS units (95% CI, 0.005–0.095; P=0.029).

**Figure 2.**
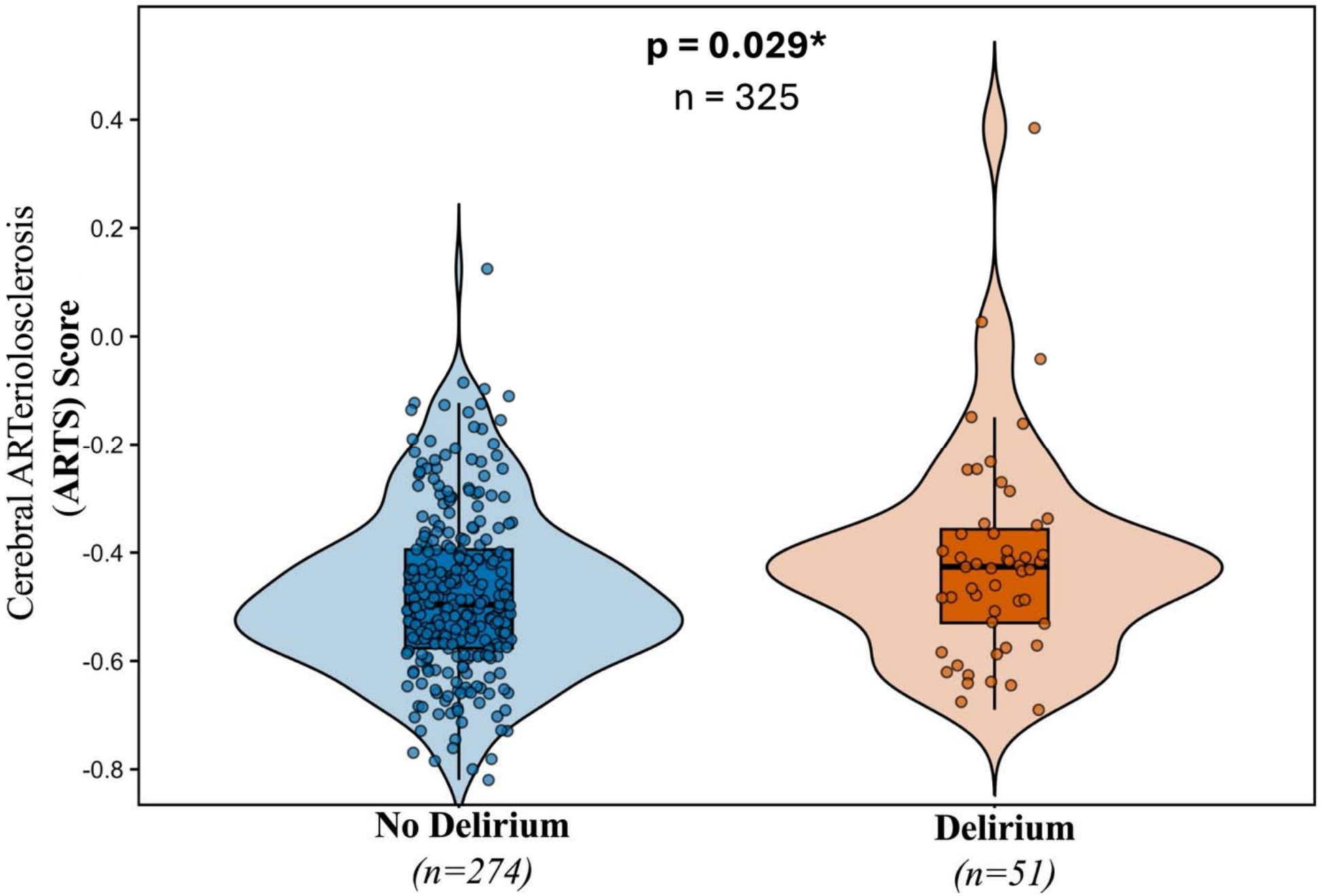
Preoperative Cerebral ARTerioloSclerosis (ARTS) Scores by Postoperative Delirium Status. The distributions of ARTS scores for those who did not develop delirium (n=274) versus those who did (n=51) are shown. The black line denotes the median, the box denotes interquartile range, and each point represents an individual participant. ARTS score distributions were compared using a two-sided Wilcoxon rank-sum test.

In a multivariable logistic regression analysis adjusting for study (n = 325; 51 delirium events), a 1-SD higher preoperative ARTS score was associated with greater odds of postoperative delirium (OR, 1.53; 95% CI, 1.14–2.04; p=0.004; Supplementary Table S3). After additionally adjusting for age, sex, surgery duration, and preoperative Montreal Cognitive Assessment (MoCA) scores, higher preoperative ARTS scores remained associated with increased odds of postoperative delirium (OR, 1.45; 95% CI, 1.02–2.08; n=320; p=0.041; Figure 3).

**Figure 3.**
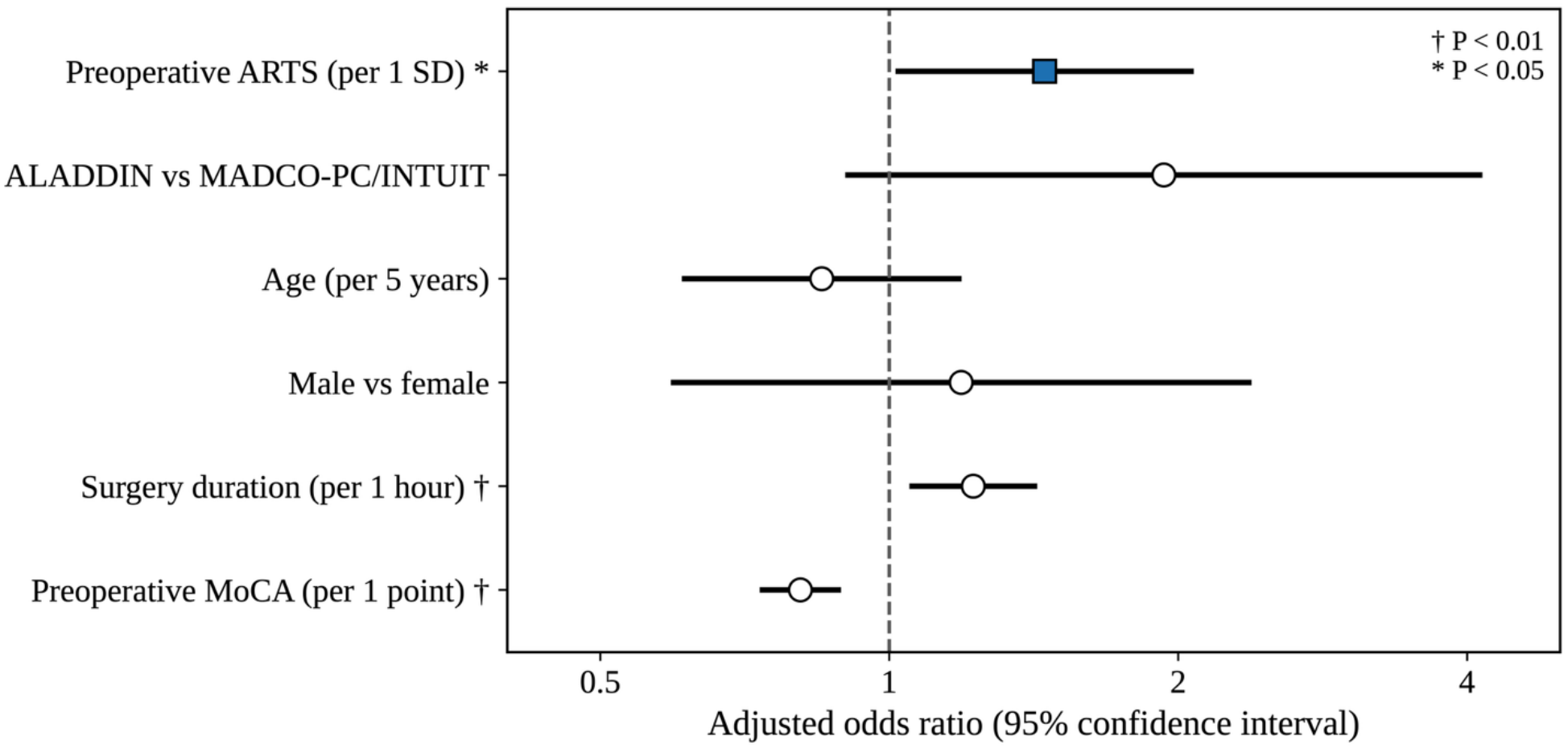
Relationship of Preoperative Cerebral ARTerioloSclerosis (ARTS) Scores with Postoperative Delirium. Points show adjusted odds ratios with 95% Wald confidence intervals from the fully adjusted logistic regression model (n = 320, 51 delirium events). A filled square marks ARTS. Open circles mark the covariates, including study (ALADDIN versus pooled MADCO-PC/INTUIT). Odds ratios are expressed per 1 SD of ARTS (0.161 units), 5 years of age, 1 hour of surgery, and 1 point of preoperative MoCA. The ARTS SD was calculated in the full primary delirium cohort (n = 325). The dashed line marks an odds ratio of 1. MoCA, Montreal Cognitive Assessment.

Predicted delirium probability increased with higher preoperative ARTS scores across the range of baseline MoCA scores (Figure 4). At a MoCA score of 25, predicted delirium probability rose from 6.5% (95% CI, 3.3-11.2) at the 2nd percentile of observed ARTS scores to 21.5% (95% CI, 10.5-34.7) at the 98th percentile. At a MoCA score of 29, predicted delirium probability rose from 2.9% (95% CI, 1.2–6.0) at the 2nd percentile of observed ARTS scores to 10.9% (95% CI, 3.7–22.1) at the 98th percentile, representing an absolute increase of 8.0 percentage points. There was no evidence that baseline MoCA modified the association between ARTS and delirium on the odds scale (ARTS × MoCA interaction p=0.31).

**Figure 4.**
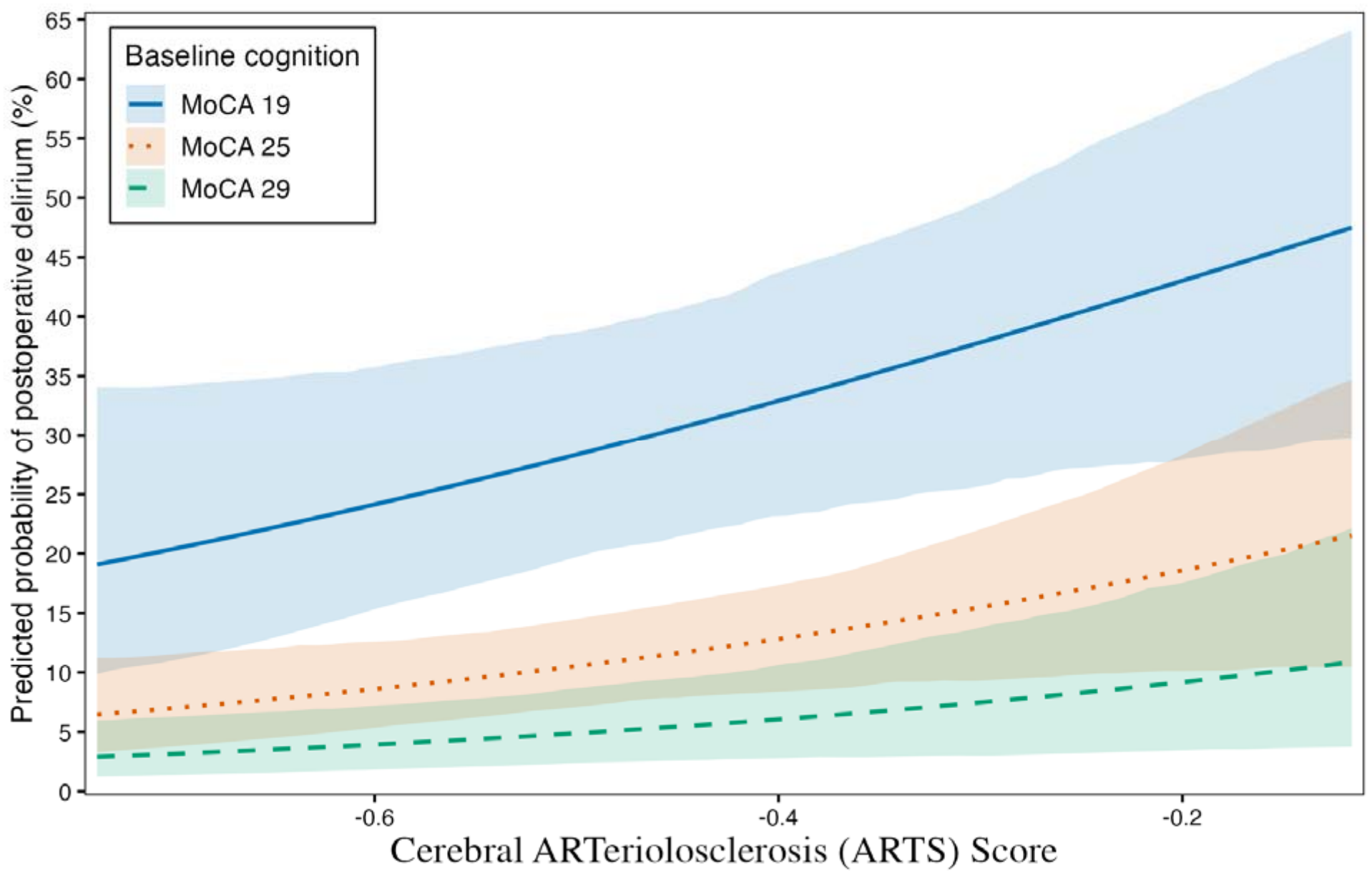
Predicted Probability of Postoperative Delirium Over the Observed Range of Preoperative Cerebral ARTerioloSclerosis (ARTS) Scores. Predicted probabilities of postoperative delirium are shown at preoperative Montreal Cognitive Assessment (MoCA) scores of 19, 25, and 29, corresponding approximately to the 10th, 50th, and 90th percentiles, respectively.

In an exploratory analysis using a previously published ARTS threshold of −0.47 derived for vascular cognitive impairment, postoperative delirium occurred in 31/150 (20.7%) above the threshold versus 20/175 (11.4%) at or below it (Pearson χ²(1)=5.21, p=0.022). The study-adjusted odds of delirium were significantly higher in participants above the -0.47 threshold (OR, 2.20; 95% CI 1.18–4.08; p=0.013; n=325), which was attenuated after additional adjustment for age, sex, surgery duration, and baseline cognition (OR, 1.99; 95% CI 0.98–4.04; p=0.058, n= 320; Table S4).

### Perioperative Blood-Brain Barrier Dysfunction

Preoperative CPAR was available for 309 participants with valid ARTS scores (median 5.71 [4.61, 7.36]) and ARTS was not associated with preoperative CPAR (Spearman’s ρ=−0.057; P=0.318; n=309; Figure 5A). Of the 115 MADCO-PC and INTUIT participants with both preoperative and 24-hour postoperative CPAR measurements (median 24-h CPAR 5.83 [4.38, 8.45]) ARTS was not associated with perioperative change in CPAR (Spearman’s ρ=0.052; P=0.578; Figure 5B).

**Figure 5.**
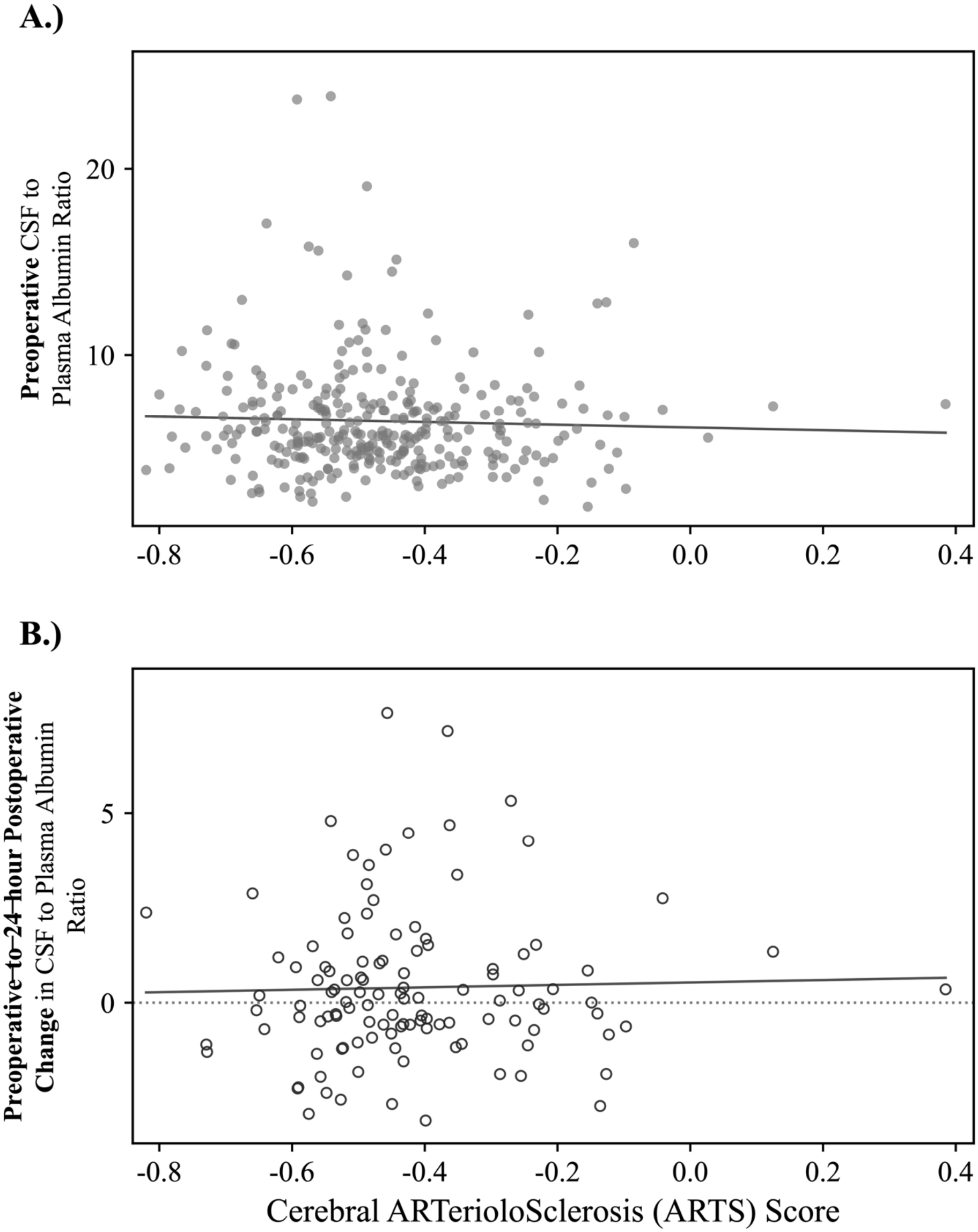
Relationship of Preoperative Cerebral Arteriolosclerosis (ARTS) Scores with Perioperative Cerebrospinal Fluid-to-Plasma Albumin Ratios (CPAR). Associations of preoperative ARTS with (A) preoperative CPAR (n=309) and (B) change in CPAR from before surgery to 24 hours after surgery (postoperative minus preoperative; n=115). Each point represents one participant. Associations were assessed using two-sided Spearman rank correlations (A: rho=−0.057, P=0.318; B: rho=0.052, P=0.578). Paired measurements were from INTUIT and MADCO-PC participants. The dotted horizontal line in panel B indicates no change in CPAR. ARTS, cerebral arteriolosclerosis score.

## Discussion

In this cohort of older noncardiac surgery patients, a higher preoperative ARTS score was associated with greater odds of postoperative delirium, even after adjustment for baseline cognitive function and other clinical factors. These findings identify cerebral small-vessel pathology as a potential marker of preoperative brain vulnerability to postoperative delirium.

These findings are consistent with the hypothesis that cerebral arteriolosclerosis may reflect reduced brain reserve, potentially through chronic tissue injury that compromises neural systems supporting attention, arousal, and cognitive function.^34–36^ Perioperative stress may unmask this underlying vulnerability, consistent with models of reduced brain reserve and delirium.^34, 35^ Because the association between ARTS and postoperative delirium persisted after adjustment for baseline cognitive function, our findings raise the possibility that ARTS captures aspects of brain vulnerability not fully reflected by preoperative global cognition. These findings support further investigation of ARTS as a marker of preoperative cerebrovascular vulnerability to delirium.

Previous neuroimaging studies support an association between CSVD and delirium vulnerability, although findings have varied across imaging measures. A retrospective study of 130 cardiac surgical patients found greater WMH burden was associated with postoperative delirium,^37^ whereas two other cohort studies found no independent association after adjustment for baseline cognition and other perioperative factors.^12, 38^ More recently, a prospective study of 804 older adults undergoing noncardiac surgery found that neuroradiologist-assessed CSVD burden was associated with postoperative delirium, with WMH and lacunes showing the strongest association with delirium after adjustment for preoperative MoCA scores and other clinical factors.^10^ The present study extends these findings by examining ARTS, an automated, reproducible MRI-derived measure validated against cerebral arteriolosclerosis at autopsy, thereby shifting the focus from conventional MRI manifestations of secondary tissue injury toward an estimate of the underlying small-vessel pathology itself.^18^ By applying this previously developed composite measure, the present study evaluates an MRI-derived estimate of cerebral arteriolosclerosis rather than individual imaging manifestations of CSVD.

BBB dysfunction represents another potential mechanism of cerebrovascular brain vulnerability to delirium. CSVD has been associated with endothelial injury and BBB dysfunction,^11, 13^ while postoperative increases in the CPAR, an indirect measure of BBB permeability, have been associated with postoperative delirium.^15, 39^ We did not re-examine relationships between CPAR and delirium because all of the 115 participants with paired preoperative and 24-hour postoperative CPAR and delirium data here were included in our prior analysis.^15^ Our prior study found that preoperative CPAR was not associated with postoperative delirium, whereas greater preoperative-to-24-hour postoperative increases in CPAR were associated with delirium independent of baseline cognition and other clinical factors.^15^

However, ARTS was not associated with preoperative CPAR or the preoperative-to-24-hour postoperative change in CPAR. Prior studies have similarly reported limited associations between CPAR and white matter hyperintensities and preclinical cerebrovascular disease.^40^ These findings suggest that ARTS-estimated cerebral arteriolosclerosis and CPAR may reflect distinct, potentially complementary aspects of cerebrovascular pathology. ARTS incorporates imaging features selected to predict neuropathologically assessed arteriolosclerosis rather than BBB permeability. Additionally, perioperative changes in BBB permeability may not be directly determined by pre-existing cerebral arteriolosclerosis burden.^15, 41^ Also, rapid postoperative changes in plasma albumin concentrations may influence CPAR independently of changes in BBB permeability.^42^ The lack of association between ARTS and CPAR change could reflect, in part, limitations of CPAR for assessing dynamic postoperative changes in BBB permeability. Finally, the relatively small number of participants with paired pre- and postoperative CPAR measurements and the global nature of CPAR also limit interpretation.

This study has several other limitations. First, its observational design supports association rather than causation, and residual confounding cannot be excluded. Second, ARTS is an MRI-derived estimate of cerebral arteriolosclerosis rather than a direct measure of cerebral arteriolosclerosis pathology, which would require neuropathologic examination. Third, participants were recruited at a single center and were younger (median age 70) and had lower median ARTS scores than the community-based cohorts in which ARTS was developed (median age 88.9).^18^ Fourth, fluctuating delirium may have been missed more often in the MADCO-PC cohort, where delirium was assessed once daily. Fifth, converting MMSE scores to MoCA-equivalent scores may have introduced measurement error in baseline cognition. Sixth, amyloid and tau biomarker status were not available for all participants, so we could not determine whether Alzheimer’s disease pathology modifies the association between cerebral arteriolosclerosis and postoperative delirium. Finally, ARTS requires diffusion MRI, which is not routinely obtained, limiting its applicability to routine preoperative risk assessment.

Future studies should evaluate ARTS in large, diverse surgical cohorts to determine whether it provides delirium-risk information beyond established risk factors. Longitudinal perioperative imaging paired with measures of endothelial dysfunction, neuroinflammation, and axonal injury may further define the pathways linking CSVD with delirium, subsequent long-term cognitive impairment, and dementia. Ultimately, distinguishing forms of preoperative brain vulnerability may support biologically informed approaches to delirium risk stratification and prevention.

## Conclusion

Higher preoperative ARTS scores were associated with postoperative delirium after adjustment for baseline cognition and other clinical factors but were not associated with preoperative CPAR or its preoperative-to-24-hour postoperative change. These findings suggest that ARTS-estimated cerebral arteriolosclerosis may represent a marker of preoperative brain vulnerability to delirium that is not fully captured by global cognitive function. Further studies are needed to validate this association and define the cerebrovascular and neural mechanisms linking cerebral arteriolosclerosis with delirium vulnerability.

## Data Availability

All data produced in the present study are available upon reasonable request to the authors.

## Supplemental Figure

**Supplementary Figure S1.**
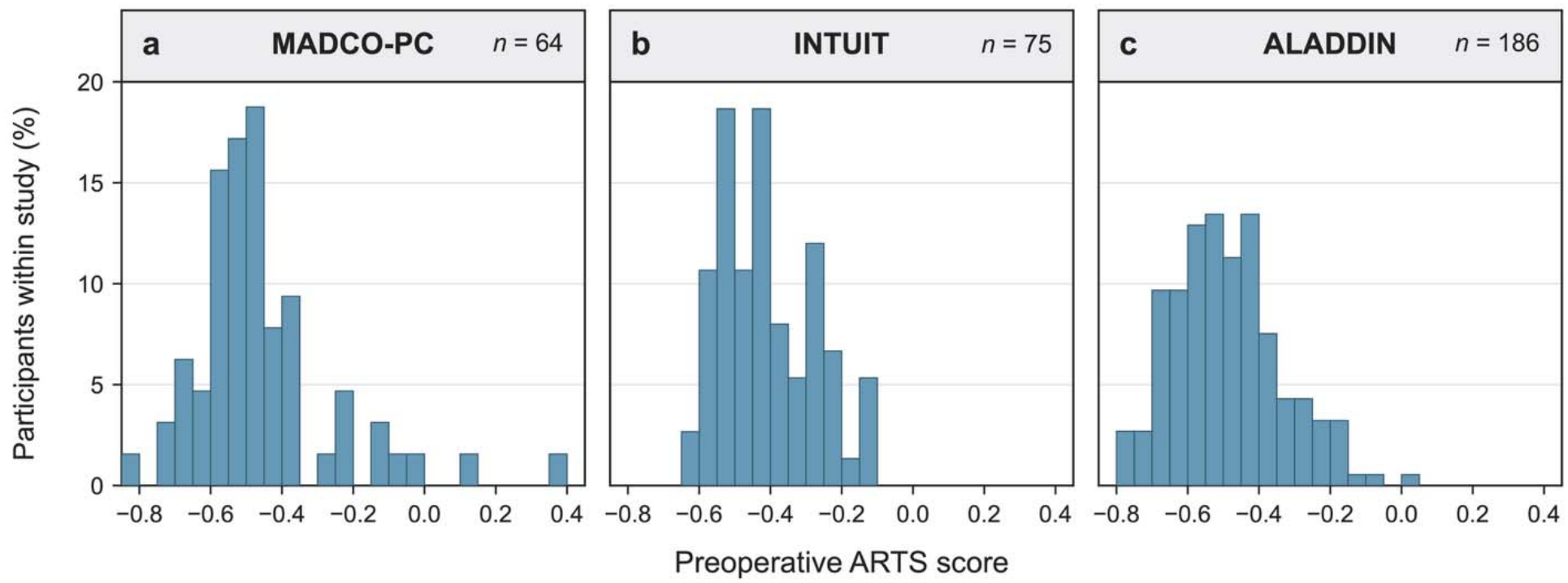
Distribution of preoperative cerebral ARTerioloSclerosis (ARTS) scores by study. Histograms show preoperative ARTS scores for the 325 participants in the primary analysis cohort from (a) MADCO-PC (*n* = 64), (b) INTUIT (*n* = 75), and (c) ALADDIN (*n* = 186). Bars show the percentage of participants within each study in each 0.05-unit ARTS score bin. All panels use the same bin boundaries and axis scales.

## Supplemental Tables

**Supplementary Table S1:** Participant characteristics by study in the primary ARTS–delirium analysis.

| **Characteristic** | **MADCO-PC<br>N=64** | **INTUIT<br>N=75** | **ALADDIN<br>N=186** |
|---|---|---|---|
| Age, years | 69 [64, 72] | 68 [64, 72.5] | 71 [67, 74] |
| Male sex, n (%) | 37 (57.8) | 33 (44.0) | 95 (51.1) |
| Female sex, n (%) | 27 (42.2) | 42 (56.0) | 91 (48.9) |
| Race, n (%) |  |  |  |
| Black | 10 (15.6) | 11 (14.7) | 24 (12.9) |
| White | 54 (84.4) | 63 (84.0) | 155 (83.3) |
| Asian | 0 (0.0) | 0 (0.0) | 2 (1.1) |
| Other | 0 (0.0) | 1 (1.3) | 5 (2.7) |
| BMI, kg/m² | 28.8 [24.8, 32.2] | 30.1 [25.8, 34.9] | 27.6 [25.0, 31.9] |
| Education, years | 16 [12, 18] | 16 [13, 17] | 16 [13, 17] |
| Preoperative MoCA | 25.5 [24.0, 25.5] | 25.5 [22.5, 28.5] | 24.0 [21.0, 26.0] |
| Charlson Comorbidity Index | 4 [3, 6] | 4 [3, 5] | 4 [3, 6] |
| Surgical service, n (%) |  |  |  |
| General | 21 (32.8) | 16 (21.3) | 58 (31.2) |
| Urology | 17 (26.6) | 13 (17.3) | 40 (21.5) |
| Thoracic | 5 (7.8) | 12 (16.0) | 39 (21.0) |
| Orthopedics | 15 (23.4) | 26 (34.7) | 32 (17.2) |
| ENT/Gyn/Plastics | 6 (9.4) | 8 (10.7) | 17 (9.1) |
| Surgery duration, h | 2.3 [1.8, 3.2] | 2.3 [1.7, 3.0] | 2.9 [1.8, 4.4] |
| Predominantly volatile anesthesia, n (%) | 35 (54.7) | 51 (68.0) | 176 (94.6) |
| Estimated blood loss, mL | 100 [24, 250] | 85 [10, 200] | 75 [10, 300] |
| aaMAC, mean (SD) | 0.75 (0.21) | 0.85 (0.19) | 0.91 (0.18) |
| aaMAC-hours | 1.53 [1.26, 2.22] | 2.03 [1.46, 3.21] | 2.69 [1.63, 4.04] |
| Delirium | 7 (10.9%) | 8 (10.7%) | 36 (19.4%) |

Primary ARTS–delirium cohort (n=325). Values are median [first quartile, third quartile], n (%), or mean (SD). Percentages use available values. Education: ALADDIN n=185; MoCA: ALADDIN n=181. Other characteristics were complete except exposure restrictions. Orthopaedics includes spine. ENT/Gyn/Plastics includes otolaryngology, gynaecology, obstetrics, and plastic surgery. aaMAC/aaMAC-hours are restricted to predominantly volatile cases: MADCO-PC 35, INTUIT 51, ALADDIN 176.
MoCA was measured in ALADDIN and crosswalked from MMSE in MADCO-PC/INTUIT. aaMAC, age-adjusted minimum alveolar concentration; ARTS, arteriolosclerosis score; BMI, body mass index; CCI, Charlson Comorbidity Index; ENT, ear, nose, and throat; MMSE, Mini-Mental State Examination; MoCA, Montreal Cognitive Assessment; SD, standard deviation.

**Supplementary Table S2:** Characteristics of included participants and available exclusions.

| **Characteristic** | **Included<br>N=325** | **n** | **Excluded†<br>N=19** | **n** |
|---|---|---|---|---|
| Age, years | 70 [66, 74] | 325 | 69.5 [68.3, 72.5] | 14 |
| Male sex, n (%) | 165 (50.8) | 325 | 8 (57.1) | 14 |
| Female sex, n (%) | 160 (49.2) | 325 | 6 (42.9) | 14 |
| Race, n (%) |  | 325 |  | 14 |
| Black | 45 (13.8) |  | 2 (14.3) |  |
| White | 272 (83.7) |  | 12 (85.7) |  |
| Asian | 2 (0.6) |  | 0 (0.0) |  |
| Other | 6 (1.8) |  | 0 (0.0) |  |
| BMI, kg/m<sup>2</sup> | 28.5 [25.1, 32.7] | 325 | 27.7 [26.3, 29.0] | 9 |
| Education, years | 16 [13, 17] | 324 | 15 [13, 17] | 14 |
| Preoperative MoCA | 25.0 [22.0, 26.0] | 320 | 24.0 [22.1, 25.5] | 14 |
| Charlson Comorbidity Index | 4 [3, 6] | 325 | 5 [4, 6] | 9 |
| Study cohort, n (%) |  | 325 |  | 19 |
| MADCO-PC | 64 (19.7) |  | 2 (10.5) |  |
| INTUIT | 75 (23.1) |  | 7 (36.8) |  |
| ALADDIN | 186 (57.2) |  | 10 (52.6) |  |
| Surgical service, n (%) |  | 325 |  | 9 |
| General | 95 (29.2) |  | 3 (33.3) |  |
| Urology | 70 (21.5) |  | 1 (11.1) |  |
| Thoracic | 56 (17.2) |  | 2 (22.2) |  |
| Orthopedics | 73 (22.5) |  | 1 (11.1) |  |
| ENT/Gyn/Plastics | 31 (9.5) |  | 2 (22.2) |  |
| Surgery duration, h | 2.6 [1.8, 4.0] | 325 | 4.2 [2.5, 6.7] | 9 |
| Predominantly volatile anesthesia, n (%) | 262 (80.6) | 325 | 7 (77.8) | 9 |
| Estimated blood loss, mL | 85 [10, 205] | 325 | 50 [15, 300] | 9 |
| aaMAC, mean (SD) | 0.88 (0.19) | 262 | 0.91 (0.09) | 7 |
| aaMAC-hours | 2.22 [1.48, 3.72] | 262 | 2.45 [1.62, 4.04] | 7 |

† We compared surgical and demographic factors of the 19 excluded participants due to either MRI quality failures (n=4) or missing postoperative delirium outcomes (n=15). Missing values were not imputed. Race/service subrows share the denominator on their group row. aaMAC/aaMAC-hours are restricted to predominantly volatile cases.
MoCA was measured in ALADDIN and crosswalked from MMSE in MADCO-PC/INTUIT. aaMAC, age-adjusted minimum alveolar concentration; ARTS, arteriolosclerosis score; BMI, body mass index; CCI, Charlson Comorbidity Index; ENT, ear, nose, and throat; MMSE, Mini-Mental State Examination; MoCA, Montreal Cognitive Assessment; SD, standard deviation.

**Supplementary Table S3.** Associations of preoperative ARTS and covariates with postoperative delirium.

| **Variable** | **Comparison or increment** | **OR (95% CI)** | **P value** |
|---|---|---|---|
| **Study-adjusted model (n = 325, 51 delirium events)** |  |  |  |
| Preoperative ARTS | Per 1 SD (0.161 units) | 1.53 (1.14–2.04) | 0.004 |
| **Fully adjusted model shown in Figure 3 (n = 320, 51 delirium events)** |  |  |  |
| Preoperative ARTS | Per 1 SD (0.161 units) | 1.45 (1.02–2.08) | 0.041 |
| Study | ALADDIN vs MADCO-PC/INTUIT | 1.93 (0.90–4.15) | 0.091 |
| Age | Per 5 years | 0.85 (0.61–1.19) | 0.344 |
| Sex | Male vs female | 1.19 (0.59–2.38) | 0.627 |
| Surgery duration | Per 1 hour | 1.22 (1.05–1.43) | 0.010 |
| Preoperative MoCA | Per 1 point | 0.81 (0.73–0.89) | <0.001 |

The study-adjusted model included ARTS and study. The fully adjusted model included all six terms shown. The ARTS SD was calculated in the 325-participant primary delirium cohort. Confidence intervals and P values use Wald methods.
ARTS, cerebral arteriolosclerosis score. CI, confidence interval. MoCA, Montreal Cognitive Assessment. OR, odds ratio. SD, standard deviation.

**Supplementary Table S4.** Associations of dichotomized preoperative ARTS threshold (−0.47) and covariates with postoperative delirium.

| **Variable** | **Comparison or increment** | **OR (95% CI)** | **P value** |
|---|---|---|---|
| **Study-adjusted model (n = 325, 51 delirium events)** |  |  |  |
| Preoperative ARTS | > −0.47 vs ≤ −0.47 | 2.20 (1.18–4.08) | 0.013 |
| **Fully adjusted model (n = 320, 51 delirium events)** |  |  |  |
| Preoperative ARTS | > −0.47 vs ≤ −0.47 | 1.99 (0.98–4.04) | 0.058 |
| Study | ALADDIN vs MADCO-PC/INTUIT | 1.68 (0.81–3.49) | 0.163 |
| Age | Per 5 years | 0.90 (0.65–1.23) | 0.497 |
| Sex | Male vs female | 1.12 (0.56–2.22) | 0.749 |
| Surgery duration | Per 1 hour | 1.23 (1.06–1.44) | 0.007 |
| Preoperative MoCA | Per 1 point | 0.81 (0.73–0.89) | <0.001 |

The study-adjusted model included the dichotomized ARTS threshold and study (Study covariate: ALADDIN vs MADCO-PC/INTUIT, OR 2.17 [95% CI 1.13–4.20], P = 0.021). The fully adjusted model included all six terms shown. Confidence intervals and P values use Wald methods.
ARTS, cerebral arteriolosclerosis score. CI, confidence interval. MoCA, Montreal Cognitive Assessment. OR, odds ratio.

## Authors’ contributions

Samuel Teshome: Conceptualization, data curation, formal analysis, methodology, visualization, and writing – original draft.

Tyler Reekes: Methodology, investigation, validation, and writing – review and editing.

Jeffrey Browndyke: Conceptualization, methodology, supervision, and writing – review and editing.

Mary Cooter Wright: Formal analysis, methodology, validation, and writing – review and editing.

Piper Boykin: Investigation, data curation, and writing – review and editing.

Noah Timko: Investigation, data curation, and writing – review and editing.

Bethany Hsia: Investigation, data curation, and writing – review and editing.

John Park: Investigation, project administration, data curation, and writing – review and editing.

Micheal Bennett: Investigation, project administration, and writing – review and editing.

Heather E. Whitson: Conceptualization, methodology, supervision, and writing – review and editing.

Harvey J. Cohen: Conceptualization, methodology, supervision, and writing – review and editing.

Joseph P. Mathew: Conceptualization, resources, supervision, and writing – review and editing.

Miles Berger: Conceptualization, funding acquisition, methodology, resources, supervision, and writing – review and editing.

Michael Devinney: Conceptualization, funding acquisition, methodology, supervision, and writing – review and editing.

## Acknowledgements

We thank the participants in the MADCO-PC, INTUIT and ALADDIN studies and the research staff and clinical teams at Duke University, Durham, NC, USA, whose work made these studies possible.

## Collaborators

Melissa Adams, Pallavi Avasarala, Sandra Au, Alana Kathryn Atkins, Chakib Ayoub, Rachele Brassard, W. Michael Bullock, Thomas Bunning, Victor Cai, Shivam Chand, Joseph Chapman, Yee Ching Vanessa Cheong, Soren Christensen, Morgan Deprizio, Lisa Einhorn, Sarada Eleswarpu, Jacqueline Emerson, Amanda Faulkner, Sabina Ferrari, Reid Funderburk, Jeffrey Gadsden, Arun Ganesh, Grant Edward Garrigues, Ashley Hall, Ashraf Habib, Refaat Hassan, Courtney Holland, Ehimemen Iboaya, Brendan Kelleher, Josiane Kerbage, Anver Khan, Rebecca Klinger, Macy Le, Jerry Liu, Brian Mendelson, Marie-Louise Meng, Kristen Monten, Judd W. Moul, David Murdoch, Devika Naphade, Mark F. Newman, Brian Ohlendorf, Nicole Pedicini, Christy Peterson, Andreea Podgoreanu, Angela Pollak, Sydney Record, David Ryu, Cina Sasannejad, Charles Scales, Mara A Serbanescu, Jamarc Simon, Shayan Smani, Melody Smith, Katherine Sweeney, Ayesha Syed, Jeffry Takla, Julie Thacker, Jake Thomas, Betty Tong, Yanne Toulgoat-Dubois, Vinith Upadhya, Keith Vandusen, Megan Wong, Rosa Yang, Christopher Young, Angelina Xiong

